# Imaging and clinical features associated with epilepsy in glioblastoma: an exploratory consensus feature-selection analysis

**DOI:** 10.64898/2026.12.11.26370244

**Authors:** Bastian Herrmann, Anton Schmick, Alexia Rizoudis, Patrick Roth, Michael Weller, Emilie Le Rhun, Ramona-Alexandra Todea, Björn Menze, Frank Kramer, Florian Kofler, Dominik Müller

## Abstract

Epileptic seizures are a frequent symptom of glioblastoma, yet it remains unclear which features are associated with epilepsy, as clinical, volumetric, spatial, and radiomic descriptors are usually examined separately. We analyzed preoperative MRI of 176 patients with glioblastoma (107 with epilepsy, which manifested at presentation in 64 and after diagnosis in 43). We segmented the tumors by fusing the outputs of four BraTS challenge algorithms and extracted 952 features from six complementary families, ranging from morphology and anatomical localization to radiomics and clinical variables. Features were selected by a consensus of univariate correlation, univariate logistic regression, and XGBoost with SHAP.

Two features were selected by all three methods: a smaller enhancing tissue volume and a lower large area emphasis of the gray-level size zone matrix of the enhancing tissue were associated with epilepsy; both associations were weak (| *r* | ≤ 0.29). This intersection required a relaxed, post hoc threshold for logistic regression and was unstable: in the correlation analysis, no feature passed false discovery rate correction in 57% of 1,000 random 80% subsamples. Both features were associated mainly with epilepsy at presentation. For epilepsy that manifested after diagnosis, no feature passed false discovery rate correction. These features are hypotheses for validation in time-resolved analyses and independent cohorts and do not form a reproducible marker set.

## 1. Introduction

Glioblastoma is the most common malignant primary brain tumor, accounting for 52.2% of all malignant tumors of the central nervous system, and has the lowest median survival of all malignant primary brain tumor types (8 months; Price et al., 2025). Seizures are a frequent presenting symptom and were reported at diagnosis in 27–29% of patients (Ahmadipour et al., 2021; Zhou et al., 2026). Epilepsy can impair quality of life (Rahman et al., 2015; Avila et al., 2024) and has been associated with longer overall survival in some cohorts (Ahmadipour et al., 2021; Zhou et al., 2026). Identifying tumor characteristics associated with epilepsy could therefore inform future risk stratification.

Epilepsy in glioblastoma has been related to clinical factors (Ahmadipour et al., 2021), to tumor volume and location (Zhou et al., 2026), and to radiomics, i.e., quantitative image features extracted in a high-throughput manner (van Griethuysen et al., 2017; Yun et al., 2025). However, these descriptor classes are typically evaluated in isolation, and relevant features are most often identified with a single feature-selection method. It therefore remains uncertain which tumor characteristics are consistently associated with epilepsy across descriptor classes and selection methods.

To address this, we propose an automated pipeline that segments glioblastomas with an ensemble of BraTS algorithms and extracts features from six complementary families, ranging from morphology and anatomical localization to radiomics and clinical variables. We combine three selection methods in a consensus and apply this approach in an exploratory analysis of 176 patients with glioblastoma.

## 2. Materials and methods

### 2.1. Dataset

Our retrospective, single-center dataset comprises 176 patients with glioblastoma diagnosed at the University Hospital Zurich between 2010 and 2014 and was drawn from a previously described glioblastoma cohort that included only isocitrate dehydrogenase (IDH)-wildtype tumors according to the 2016 WHO classification (Mastall et al., 2021); patients with a diagnosis of epilepsy before the tumor diagnosis had been excluded from that cohort. The present analysis was approved by the Ethics Committee of the Canton of Zurich (KEK-2023-00532). The source cohort included 16 patients with status epilepticus who were identified through the institutional EEG database and added to the consecutive series (Mastall et al., 2021); these patients are part of the present cohort. For each patient, preoperative MRI with four anatomical sequences was available: native T1-weighted (T1), contrast-enhanced T1-weighted (T1CE), T2-weighted (T2), and fluid-attenuated inversion recovery (FLAIR).

Of the 249 patients in the source cohort, we excluded patients with invalid or duplicate identifiers (17 patients), epilepsy status missing in the registry (1 patient), unavailable or incomplete preoperative MRI (8 patients), and incomplete segmentation outputs (13 patients). After visual review of the images and segmentations (Section 2.2), a further 34 patients were excluded because of insufficient image or segmentation quality, leaving 176 patients (Appendix A, Figure A1). The excluded and the analyzed patients did not differ in the frequency of epilepsy (22/34 patients, 65%, vs. 107/176 patients, 61%).

The primary endpoint was epilepsy as coded in the institutional database according to the practical definition of the International League Against Epilepsy (ILAE; Fisher et al., 2014), under which a single unprovoked seizure suffices in a patient with a brain tumor; it was recorded irrespective of its timing relative to the first preoperative MRI. Epilepsy at presentation was defined as epilepsy that manifested before surgery and led to the diagnosis of the tumor, and epilepsy after diagnosis as epilepsy that manifested after surgery. The date of epilepsy manifestation is the date of the seizure that led to the diagnosis of epilepsy (Mastall et al., 2021). This exploratory analysis investigated whether MRI-derived and clinical features were associated with epilepsy, treating epilepsy status as a binary outcome without incorporating the time to epilepsy manifestation.

All scans were processed with the `preprocessing` package of BrainLesion Suite (Kofler et al., 2025b): DICOM series were converted to NIfTI, co-registered to the T1CE sequence, registered to the SRI24 atlas space (Rohlfing et al., 2010), skull-stripped using HD-BET (Isensee et al., 2019), and intensity-normalized. An overview of the complete pipeline is shown in Figure 1.

**Figure 1:**
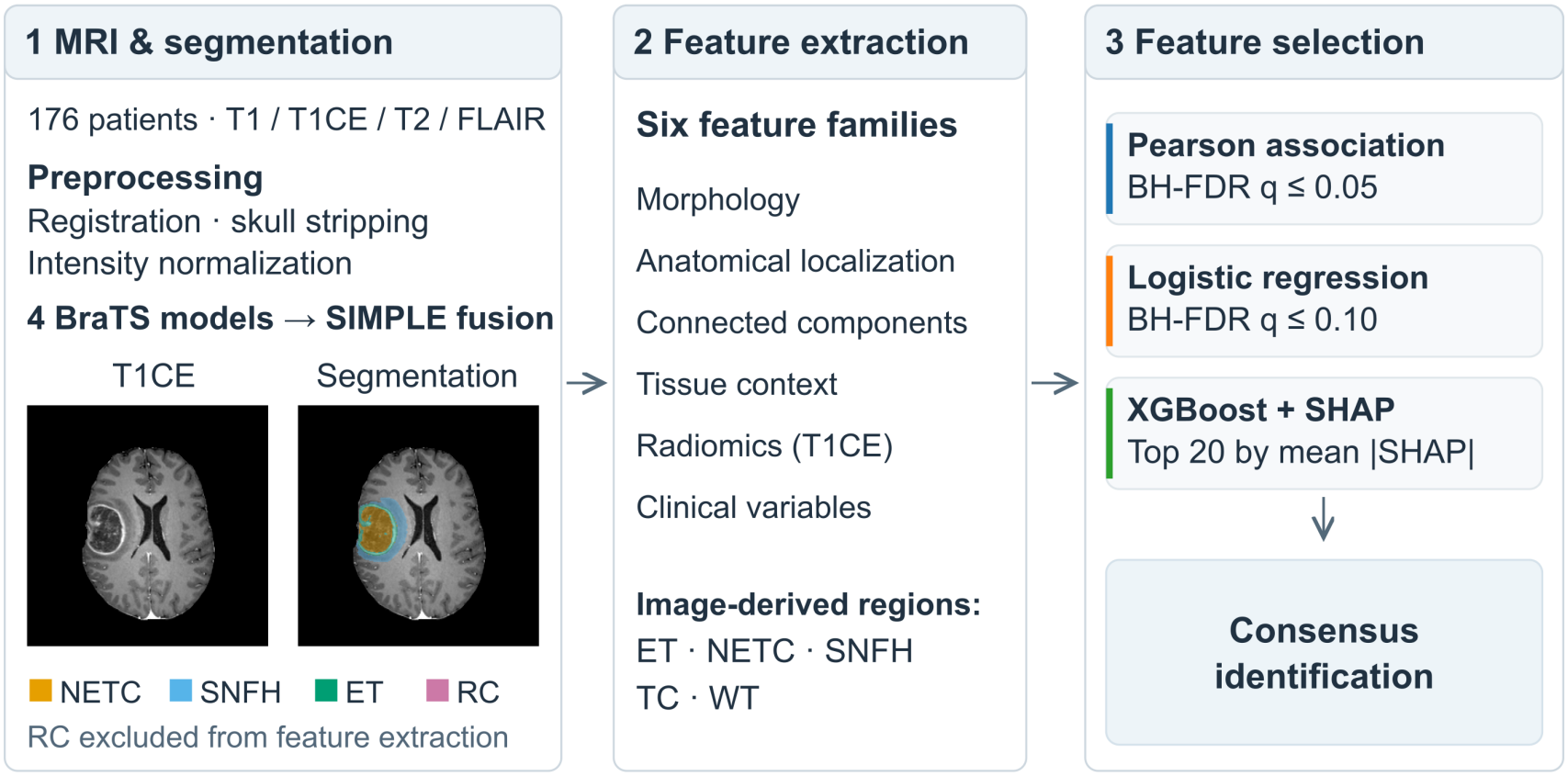
Overview of the consensus feature-selection pipeline for identifying MRI-derived and clinical features associated with epilepsy in patients with glioblastoma. Starting from the first preoperative MRI, the workflow comprises preprocessing, tumor segmentation using four BraTS algorithms followed by SIMPLE fusion, and extraction of six feature families. Three feature-selection methods are then applied to identify candidate features associated with binary epilepsy status (patients with versus without epilepsy, irrespective of its timing). The resulting consensus candidates are intended to inform subsequent development and validation of epilepsy prediction models.

### 2.2. Tumor segmentation

Tumor regions were segmented using BraTS Orchestrator (Kofler et al., 2025a). We applied the four top-ranked algorithms of the BraTS 2025 adult glioma pre- and post-treatment segmentation task, which builds on the 2024 post-treatment challenge (de Verdier et al., 2024): the first-ranked (Jain et al., 2026) and second-ranked (Qu et al., 2026) algorithms, and the two third-ranked algorithms (Jin and Peng, 2026; Celaya et al., 2026). This is intended to make the downstream features less dependent on the errors of any single model. The four candidate segmentations were fused with the SIMPLE algorithm (Langerak et al., 2010) as implemented in the BraTS Toolkit fusionator (Kofler et al., 2020), with equal initial weights. For each label, SIMPLE starts from a majority-vote consensus and then iteratively weights each candidate by its Dice agreement with the current consensus. Candidates that agree poorly are excluded, which yields the final consensus segmentation. The fused masks follow the BraTS label convention (de Verdier et al., 2024): non-enhancing tumor core (NETC), surrounding non-enhancing T2/FLAIR hyperintensity (SNFH), and enhancing tissue (ET). From these, we derived the composite regions tumor core (TC = ET ∪ NETC) and whole tumor (WT = ET ∪ NETC ∪ SNFH). The resection cavity label was not used for feature extraction. All fused segmentations were reviewed visually by a neurologist (A.S.), who was blinded to epilepsy status; the patients excluded after this review are reported in Section 2.1. Images and masks were analyzed in the 1 mm isotropic SRI24 space (BrainLes preprocessing v0.6.10, cubic spline interpolation for images and masks, PyRadiomics v3.1.1.dev111).

### 2.3. Quantitative feature extraction

We extracted 952 features from six complementary families (Table 1), computed from the fused segmentation in SRI24 space. Anatomical localization was encoded with the 56 regions of the LPBA40 atlas (Shattuck et al., 2008). Connected components were determined with cc3d (Silversmith, 2021) using 26-connectivity, i.e., voxels sharing a face, edge, or corner belong to the same component. Tissue context features combine the SRI24 gray matter (GM), white matter (WM), and cerebrospinal fluid (CSF) probability maps (Rohlfing et al., 2010) with the HD-BET brain mask. Because these maps are population priors, the features describe the expected tissue composition at the tumor location. Radiomic features were extracted from the unfiltered T1CE images with PyRadiomics (van Griethuysen et al., 2017) after z-score normalization (scale factor 100, outliers clipped at *±*3 standard deviations), using a bin width of 25. Clinical variables comprised age at diagnosis, sex, O^6^-methylguanine-DNA methyltransferase (MGMT) promoter methylation status, Karnofsky performance status (KPS), and extent of resection. KPS was recorded at the first postoperative neuro-oncological assessment, and extent of resection was defined radiographically from contrast enhancement on postoperative CT or MRI obtained within 72 h (Mastall et al., 2021). Categorical variables were one-hot encoded, with unavailable MGMT status as a separate category.

**Table 1:** Extracted feature families. Unless stated otherwise, features were computed for ET, NETC, SNFH, TC, and WT. ET, enhancing tissue; NETC, non-enhancing tumor core; SNFH, surrounding non-enhancing T2/FLAIR hyperintensity; TC, tumor core; WT, whole tumor; LPBA40, LONI Probabilistic Brain Atlas; GM, gray matter; WM, white matter; CSF, cerebrospinal fluid; T1CE, contrast-enhanced T1-weighted; GLCM, gray-level co-occurrence matrix; GLRLM, gray-level run-length matrix; GLSZM, gray-level size zone matrix; GLDM, gray-level dependence matrix; NGTDM, neighboring gray tone difference matrix; KPS, Karnofsky performance status; MGMT, O^6^-methylguanine-DNA methyltransferase.

| Family | Description | *n* |
|---|---|---|
| Morphology | Volume, marching-cubes surface area, surface-to-volume ratio, centroid distance to brain center; six volume ratios between regions | 26 |
| Localization | Overlap volume and fraction per LPBA40 region (WT, SNFH, TC); number of involved regions, over-lap volume and fraction of the maximum-overlap re-gion (ET, TC, WT) | 345 |
| Connected components | Component count, multifocality, total, largest, and second-largest component volume, largest-component fraction; components touching and within each LPBA40 region (ET, TC, WT) | 384 |
| Tissue context | Probability-weighted GM, WM, and CSF volumes and fractions of brain and tumor regions, GM-to-WM ratio; brain surface contact and distance to the brain surface (ET, TC, WT) | 60 |
| Radiomics | 25 descriptors on T1CE: shape (7), first-order (7), GLCM (4), GLRLM (2), GLSZM (2), GLDM (1), NGTDM (2) | 125 |
| Clinical | Age, KPS, sex, MGMT promoter methylation sta-tus, extent of resection (biopsy, partial, subtotal, gross total; the category “none” was empty) | 12 |
| Total |  | 952 |

### 2.4. Feature selection by consensus

Because no single ranking method can be considered definitive, we applied three feature-selection methods and combined their results by consensus. All methods operated on the same feature table of 176 patients. Epilepsy status served exclusively as the binary target, while variables directly encoding epilepsy or its timing (epilepsy at presentation, epilepsy after diagnosis, and the date of epilepsy manifestation) were excluded from the predictor set to prevent target leakage. The feature table contained vital status at last follow-up and atlas region identifiers. Both were excluded: vital status is not known at the time of the preoperative MRI, and region identifiers are categorical labels.

#### Univariate correlation

For each feature, we computed the Pearson correlation with the binary epilepsy label, which corresponds to the point-biserial correlation. Features with fewer than 20 available values or zero variance were skipped, and missing values were handled by pairwise exclusion. Because testing several hundred features at a significance level of 0.05 would yield many false positives by chance alone, we adjusted the p-values with the Benjamini–Hochberg procedure (Benjamini and Hochberg, 1995), which controls the expected proportion of false positives among the selected features (false discovery rate, FDR). Features with an adjusted p-value (*q*) ≤ 0.05 were selected.

#### Univariate logistic regression

For each feature, we fitted a logistic regression model with the feature as the only predictor and assessed its coefficient with a Wald test. The same inclusion criteria and FDR correction were applied. Because no feature reached an adjusted p-value ≤ 0.05 with this method, we selected features with an adjusted p-value ≤ 0.10; this threshold was set after inspecting the results and is more lenient than for the correlation analysis.

#### XGBoost and SHAP

To also capture non-linear relationships and feature interactions, we trained a gradient-boosted tree classifier (XGBoost; Chen and Guestrin, 2016). Beforehand, we reduced redundancy by removing every feature that correlated with a preceding feature in the table at |*r*| *>* 0.8, leaving 305 features. The data were split 50 times, with different random seeds, into a stratified training set (80%, *n* = 140) and a held-out set (20%, *n* = 36). Missing values were imputed iteratively and features were standardized, both fitted on the training set. Class imbalance was addressed with balanced sample weights. The model (maximum depth 3, learning rate 0.03, row and column subsampling of 0.8 and 0.5, L1 and L2 regularization of 10) was trained with up to 5,000 trees and early stopping after 200 rounds without improvement of the log loss on the held-out set. Feature importance was quantified as the mean absolute SHapley Additive exPlanations (SHAP) value (Lundberg and Lee, 2017) on the held-out set of each split and averaged over the 50 splits; the 20 top-ranked features were selected, and the proportion of splits in which a feature ranked among the top 20 with a non-zero SHAP value was recorded as a measure of stability. Because the held-out sets were also used for early stopping, the models served solely to rank features.

#### Consensus

For each feature, we counted the number of methods that selected it (0– 3). Features selected by at least two methods were regarded as convergent (Figure 2). Agreement between selection procedures does not by itself establish robustness or a causal relationship with epilepsy, particularly because the two univariate methods test the same marginal association.

**Figure 2:**
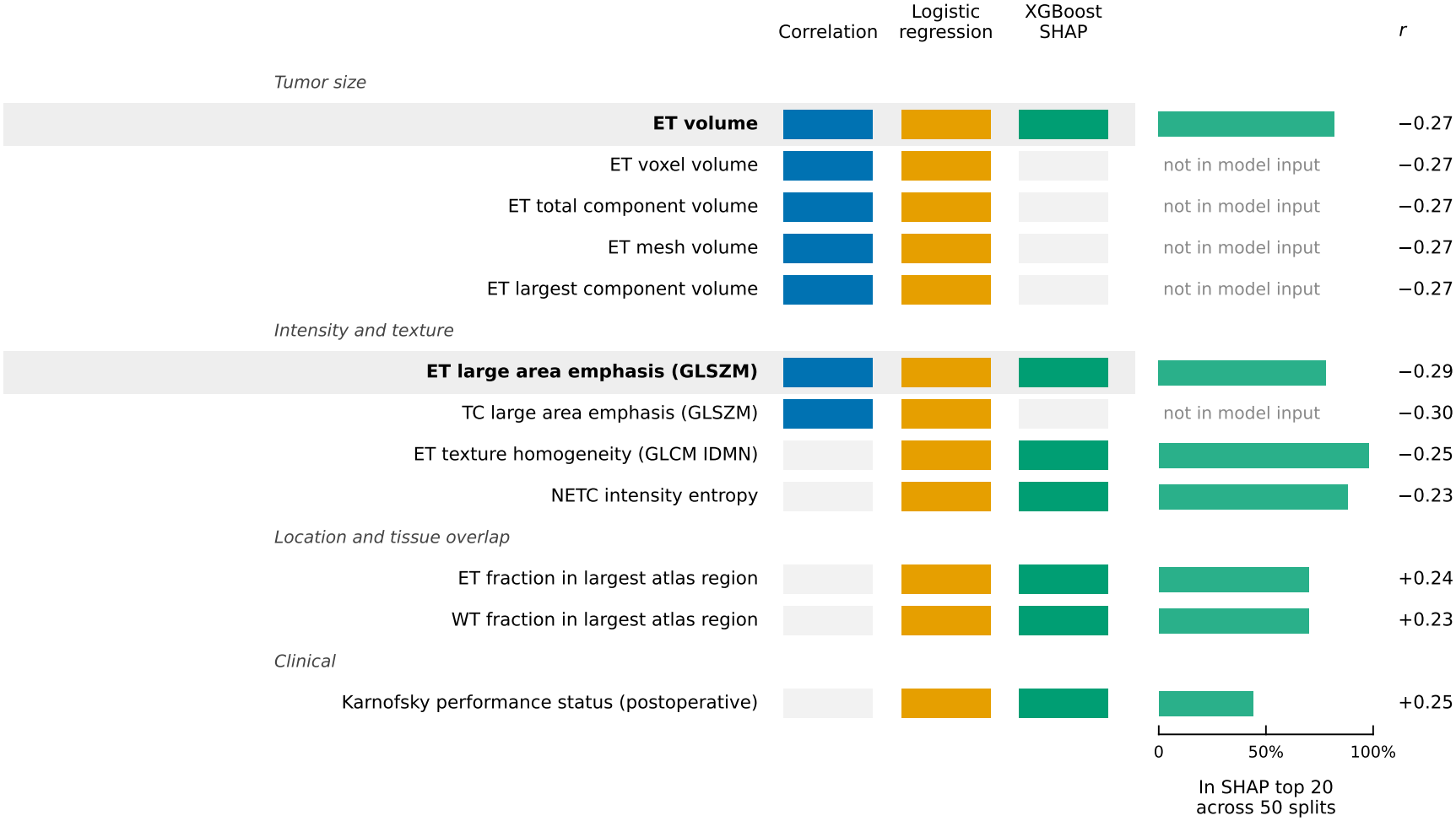
Features selected by at least two of the three methods (12 of the 43 features selected by any method). Colored cells mark selection by correlation (*q* ≤ 0.05), logistic regression (*q* ≤ 0.10), and XGBoost SHAP (top 20 by mean absolute SHAP value over 50 splits); bold, shaded rows were selected by all three. Bars give the proportion of the 50 splits in which a feature ranked among the SHAP top 20; features removed by the correlation filter before XGBoost are marked as not in the model input. *r*: Pearson correlation with epilepsy. ET, enhancing tissue; TC, tumor core; WT, whole tumor.

#### Sensitivity analyses and secondary endpoints

Confidence intervals for correlations were obtained with the Fisher z-transformation. To assess the stability of the correlation selection, we drew 1,000 simple random subsamples of 80% of the patients without stratification and, within each subsample, retested all eligible features and recomputed the FDR correction; this assesses the correlation step, not the three-method consensus. Two secondary endpoints were analyzed with the same three methods: epilepsy at presentation (64 patients) versus all 112 patients without epilepsy at presentation, and epilepsy after diagnosis (43 patients) versus the 69 patients without epilepsy, excluding the 64 patients with epilepsy at presentation. FDR correction, the correlation filter before XGBoost, and the 50 splits were applied within each endpoint, and both analyses are exploratory. Because KPS and extent of resection were recorded after surgery, epilepsy at presentation was also analyzed without these variables. For the two features selected by all three methods for the primary endpoint, we additionally estimated the association with epilepsy after diagnosis in competing-risk models from the date of surgery, with death without epilepsy as the competing event (cause-specific Cox and Fine–Gray subdistribution hazard models); six patients without a recorded date of epilepsy manifestation were excluded from these models. For the primary endpoint, partial correlations adjusted for log-transformed WT volume were also computed for these two features.

## 3. Results

### Cohort

The 176 analyzed patients had a median age at diagnosis of 62 years (interquartile range [IQR] 53.0–72.0), and 35.2% were female. The median postoperative KPS was 70 (IQR 67.5–80), and extent of resection was gross total in 46, subtotal in 73, partial in 11, and biopsy only in 46 patients. MGMT promoter status was methylated in 44 (25.0%), unmethylated in 56 (31.8%), and not available in 76 (43.2%) patients. Median overall survival from surgery was 13.4 months (95% CI 12.2–15.2; 149 deaths). Epilepsy was diagnosed in 107 patients (60.8%), at presentation in 64 and after diagnosis in 43, and 69 patients (39.2%) did not have epilepsy. In four patients, the seizure that led to the diagnosis of epilepsy occurred within 7 days after surgery. Median follow-up from surgery to the last contact was 14.4 months in patients with epilepsy and 9.1 months in patients without epilepsy.

### Individual methods

The univariate correlation analysis selected 7 features, all with weak associations (|*r*| = 0.27–0.30). The univariate logistic regression selected 30 features, with in-sample areas under the receiver operating characteristic curve (AUCs) between 0.61 and 0.69. Of the 305 features entering the XGBoost model, 241 received a non-zero mean absolute SHAP value averaged over the 50 splits. The three highest-ranked features were the mean distance of TC to the brain surface, the inverse difference moment normalized (IDMN) of the gray-level co-occurrence matrix of ET, and the first-order entropy of NETC, which ranked among the top 20 in 96%, 98%, and 88% of splits. The two univariate methods largely agreed, with 7 features selected by both, whereas the SHAP top 20 shared only 2 features with the correlation analysis and 7 with the logistic regression.

### Consensus

In total, 43 features were selected by at least one method, 12 by at least two, and 2 by all three methods (Figure 2). The 12 convergent features cover five of the six feature families; no tissue context feature was convergent. However, 5 of them are absolute volume measures of ET, namely region volume, component volumes, and PyRadiomics shape volumes, so a substantial part of the convergence reflects tumor volume captured by several redundant features. Beyond volume, convergent features included texture descriptors of ET and TC, the first-order entropy of NETC, the fraction of ET and WT in the largest atlas region, and KPS.

The two features selected by all three methods, ET volume and the large area emphasis (LAE) of the gray-level size zone matrix (GLSZM) of ET, belong to two of the six feature families (Table 2). Both reached an FDR-adjusted p-value of 0.045 in the correlation analysis. At *q* ≤ 0.05, logistic regression selected no feature, so the three-method intersection depends on the relaxed threshold. A larger ET volume and a higher ET LAE, i.e., larger zones of homogeneous intensity, were observed more often in patients without epilepsy. Both associations were weak (|*r*| ≤ 0.29, AUC ≤ 0.69). After adjustment for log-transformed WT volume, the associations remained of similar size (Table 2). ET LAE and ET volume are correlated with each other (Spearman 0.74). In 57% of the 1,000 subsamples, no feature passed FDR correction; ET LAE and ET volume were selected in 35% and 29% of subsamples, respectively. Across the 50 XGBoost splits, these two features ranked among the SHAP top 20 in 78% and 82% of splits; an intersection based on any single split would have contained 0 to 2 features (median 2).

**Table 2:**
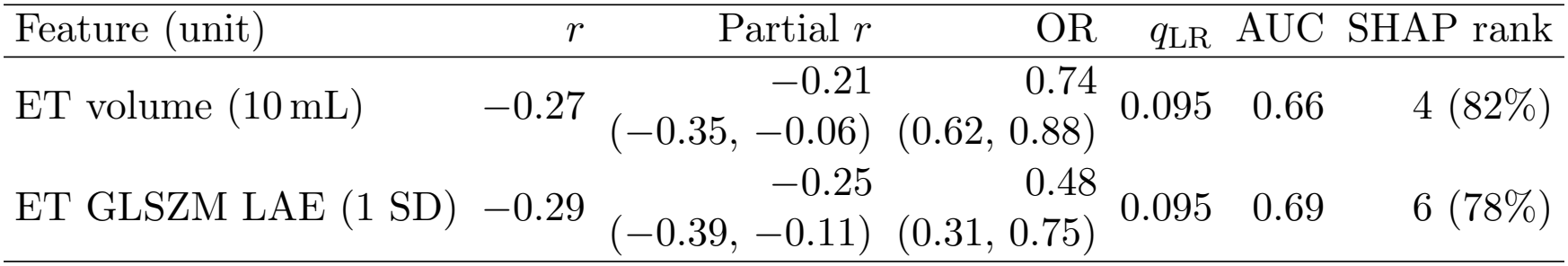
Features selected by all three methods. *r*: Pearson correlation with epilepsy; partial *r*: adjusted for log-transformed WT volume; OR: univariate odds ratio per stated unit; 95% confidence intervals in parentheses; *q*_LR_: FDR-adjusted p-value of the logistic regression; AUC: in-sample AUC of the univariate logistic regression; SHAP: rank by mean absolute SHAP value over 50 splits (proportion of splits in the top 20). Estimates are based on 176 patients. Confidence intervals are nominal and not adjusted for feature selection or multiple testing. ET GLSZM LAE per standard deviation (4.8 *×* 10^5^).

| Feature (unit) | *r* | Partial *r* | OR | *q*<sub>LR</sub> | AUC | SHAP rank |
|---|---|---|---|---|---|---|
| ET volume (10 mL) | −0.27 | −0.21<br>(−0.35, −0.06) | 0.74<br>(0.62, 0.88) | 0.095 | 0.66 | 4 (82%) |
| ET GLSZM LAE (1 SD) | −0.29 | −0.25<br>(−0.39, −0.11) | 0.48<br>(0.31, 0.75) | 0.095 | 0.69 | 6 (78%) |

### Secondary endpoints

For epilepsy at presentation (64 vs. 112 patients), 71 features passed FDR correction in the correlation analysis and 84 in the logistic regression (71 in both). Eleven features were selected by all three methods (Table 3): the volume of ET and SNFH, the maximum 3D diameter of ET, the surface-to-volume ratio of TC and WT, the fraction of ET and WT in a single atlas region, the number of atlas regions involved by ET, the NGTDM coarseness of SNFH and WT, and the GLSZM large area emphasis of WT. Patients with epilepsy at presentation thus had smaller and more concentrated tumors. Without KPS and extent of resection, the same eleven features were selected by all three methods. For epilepsy after diagnosis (43 vs. 69 patients), no feature passed FDR correction (smallest *q* = 0.21 for correlation and 0.48 for logistic regression), no feature was selected in 97% of the 1,000 subsamples, and XGBoost retained no tree in 21 of the 50 splits, so no SHAP ranking is reported for this endpoint. Both three-method features selected for the primary endpoint were associated with epilepsy at presentation (ET volume *r* = −0.31, *q* = 0.001; ET LAE *r* = −0.24, *q* = 0.021) but not with epilepsy after diagnosis (*q* ≥ 0.94; Table 4). In the competing-risk analysis (106 patients; 37 with epilepsy after diagnosis, 57 deaths without epilepsy), the cumulative incidence of epilepsy was 23.1% at 6 months and 31.7% at 12 months after surgery. Neither ET volume (cause-specific hazard ratio per 10 mL 0.90, 95% CI 0.76–1.07; subdistribution hazard ratio 0.95, 0.82–1.09) nor ET LAE (per 1 SD: 0.78, 0.53–1.14; and 0.74, 0.45–1.22) was associated with epilepsy after diagnosis.

**Table 3:** Features selected by all three methods for epilepsy at presentation (64 vs. 112 patients). *r*: Pearson correlation; *q*_corr_, *q*_LR_: FDR-adjusted p-values of the correlation and the logistic regression; AUC: in-sample AUC of the univariate logistic regression; SHAP: rank by mean absolute SHAP value over 50 splits (proportion of splits in the top 20).

| Feature | *r* | *q*<sub>corr</sub> | *q*<sub>LR</sub> | AUC | SHAP |
|---|---|---|---|---|---|
| TC surface-to-volume ratio | 0.23 | 0.025 | 0.065 | 0.70 | 1 (98%) |
| WT NGTDM coarseness | 0.28 | 0.004 | 0.024 | 0.70 | 3 (90%) |
| ET maximum 3D diameter | −0.28 | 0.004 | 0.008 | 0.68 | 5 (82%) |
| ET number of atlas regions involved | −0.32 | 0.001 | 0.003 | 0.69 | 6 (80%) |
| ET volume | −0.31 | 0.001 | 0.003 | 0.71 | 7 (80%) |
| WT fraction in max. atlas region | 0.33 | 0.001 | 0.003 | 0.68 | 8 (68%) |
| SNFH NGTDM coarseness | 0.28 | 0.004 | 0.011 | 0.69 | 9 (86%) |
| WT GLSZM large area emphasis | −0.25 | 0.015 | 0.026 | 0.69 | 10 (72%) |
| SNFH volume | −0.30 | 0.002 | 0.004 | 0.69 | 11 (82%) |
| WT surface-to-volume ratio | 0.23 | 0.025 | 0.059 | 0.68 | 12 (80%) |
| ET fraction in max. atlas region | 0.29 | 0.002 | 0.007 | 0.67 | 14 (32%) |

**Table 4:**
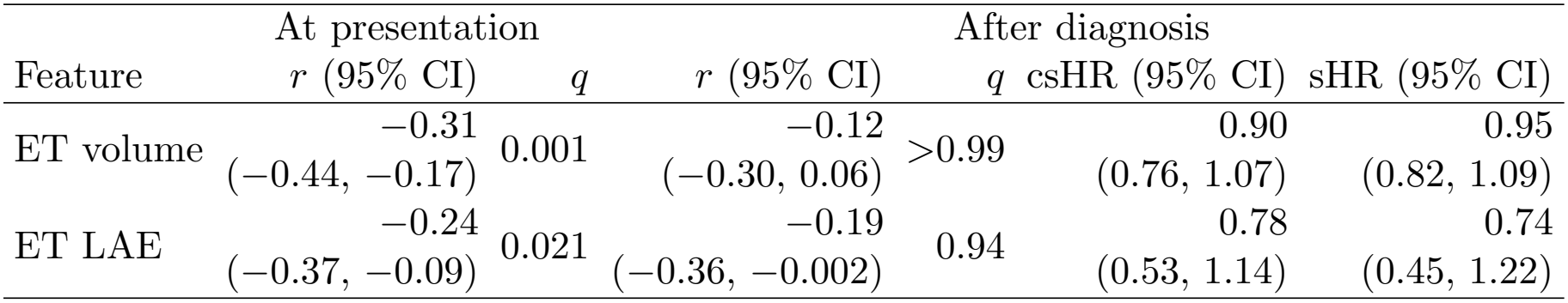
Features selected by all three methods for the primary endpoint, by secondary endpoint. At presentation: 64 patients with epilepsy at presentation vs. 112 without; after diagnosis: 43 patients with epilepsy after diagnosis vs. 69 without epilepsy. *r* (95% CI): Pearson correlation; *q*: FDR-adjusted p-value of the correlation within each endpoint. csHR and sHR (95% CI): cause-specific and subdistribution hazard ratios for epilepsy after diagnosis from surgery, with death without epilepsy as the competing event (106 patients, 37 events), per 10 mL ET volume and 1 SD ET LAE.

|  | At presentation |  | After diagnosis |  |  |  |
| Feature | *r* (95% CI) | *q* | *r* (95% CI) | *q* | csHR (95% CI) | sHR (95% CI) |
|---|---|---|---|---|---|---|
| ET volume | −0.31<br>(−0.44, −0.17) | 0.001 | −0.12<br>(−0.30, 0.06) | >0.99 | 0.90<br>(0.76, 1.07) | 0.95<br>(0.82, 1.09) |
| ET LAE | −0.24<br>(−0.37, −0.09) | 0.021 | −0.19<br>(−0.36, −0.002) | 0.94 | 0.78<br>(0.53, 1.14) | 0.74<br>(0.45, 1.22) |

## 4. Discussion

Combining six feature families with three selection methods, we found weak associations between epilepsy and features from several domains. However, the two-feature intersection depended on a relaxed threshold for logistic regression and was not reproducible under subsampling. These features are therefore hypotheses for validation. Their associations remained of similar size after adjustment for WT volume, but whether they carry independent information was not tested in a multivariable model.

Our findings agree with previous studies in glioblastoma. Zhou et al. (2026) reported smaller tumor volumes, particularly in deep structures, and a larger cortical tumor proportion in patients presenting with seizures. These observations are partly consistent with ours: a smaller ET volume was associated with epilepsy, whereas neither deep-structure involvement nor the distance to the brain surface was among the convergent features. Location entered the analysis as overlap with 56 atlas regions, and cortical involvement only indirectly, through distance to and contact with the brain surface and atlas-based gray matter fractions. The multiple-testing burden of many region features and the lack of lobe or eloquent-cortex variables may have obscured location effects. For epilepsy at presentation, a shorter distance of ET to the brain surface passed both univariate methods (*q* = 0.021 and 0.032) but was removed by the correlation filter before XGBoost. Smaller contrast-enhancing tumor volumes in patients with preoperative seizures (Bette et al., 2020) point in the same direction. In addition, a higher ET and WT concentration were among the convergent features. Ahmadipour et al. (2021) reported that a higher preoperative KPS was independently associated with seizures at onset, in line with our KPS finding; because our KPS was recorded postoperatively, the comparison is indirect.

The image-derived associations came mainly from epilepsy at presentation, which is compatible with earlier diagnosis of tumors that present with seizures. For epilepsy after diagnosis, neither ET volume nor ET LAE was associated with epilepsy in the cause-specific or the subdistribution hazard models (Table 4). Yun et al. (2025) analyzed radiomics of the contrast-enhancing tumor, the peritumoral region, and normal-appearing white matter in 451 patients; our analysis adds a joint assessment of morphology, localization, tissue context, radiomics, and clinical variables in one cohort. ET and WT concentration depend on LPBA40 parcel sizes. A higher ET LAE indicates larger zones of homogeneous intensity, i.e., a coarser texture. LAE, IDMN, and the first-order entropy of NETC describe local texture and intensity heterogeneity under this extraction setting and do not identify a biological mechanism.

The consensus among feature-selection methods must be viewed with several caveats. Five of the 12 convergent features measure ET volume and thus largely the same tumor property, and ET LAE also partly reflects ET size (Spearman 0.74 with ET volume). The agreement between the two univariate methods is largely redundant, as logistic regression selected all seven features selected by the correlation analysis; multivariable information comes only from XGBoost with SHAP. Because the correlation filter retained only one feature per correlated group, any feature selected by SHAP likely acts as a surrogate for several related features. Finally, agreement between methods alone is not evidence of robustness or causality.

Limitations include the retrospective single-center cohort, the moderate sample size, and the lack of external validation. Because the 16 patients with status epilepticus were added from an EEG database, epilepsy is more frequent in our cohort (61%) than in a purely consecutive series. Segmentation and registration errors propagate into all image-derived features, and residual errors remained in 11 of the 176 analyzed patients (lateral ventricle segmented as SNFH in 10, imprecise segmentation in 1); tissue context features rely on atlas priors. The logistic regression used a more lenient FDR threshold, and the SHAP ranking, although averaged over 50 splits, relies on held-out sets that also served for early stopping. KPS and extent of resection were recorded at the first postoperative neuro-oncological assessment and therefore after the manifestation of epilepsy at presentation. The primary endpoint combined epilepsy at presentation and after diagnosis. Epilepsy after diagnosis can also arise from surgery, tumor progression, or radiotherapy, which preoperative MRI does not capture; this may explain why no feature was selected for this endpoint. Follow-up was longer in patients with epilepsy (Section 3), in line with the longer survival reported in patients with glioblastoma and epilepsy at presentation (Berendsen et al., 2016; Pallud et al., 2024); in our source cohort, epilepsy without status epilepticus was not independently associated with survival (Mastall et al., 2021). Longer survival also prolongs the time at risk of epilepsy after diagnosis, and the competing-risk analysis addresses this only for the two candidate features and rests on 37 events. The univariate selection was unstable under resampling, the SHAP top-20 cutoff is arbitrary, and the correlation filter retains whichever correlated feature appears first in the table.

Future work will address time-to-event selection across all features and a multivariable model restricted to preoperative information, which could identify patients at increased risk of epilepsy after surgery for closer neurological follow-up. Further steps are radiomics of the peritumoral region and further sequences, which Yun et al. (2025) found to be associated with epilepsy, and the application of our pipeline to patients with brain metastases or meningioma.

## Data Availability

Data are available from the corresponding author upon reasonable request.

## Acknowledgments

We thank the patients who provided their consent for data use, without whom this study would not have been possible. This work was supported by Anna Valentina Lioba Eleonora Claire Javid Mamasani and the Gemeinnützige Hertie Stiftung (F.K.).

## Appendix A. Patient selection

**Figure A1:**
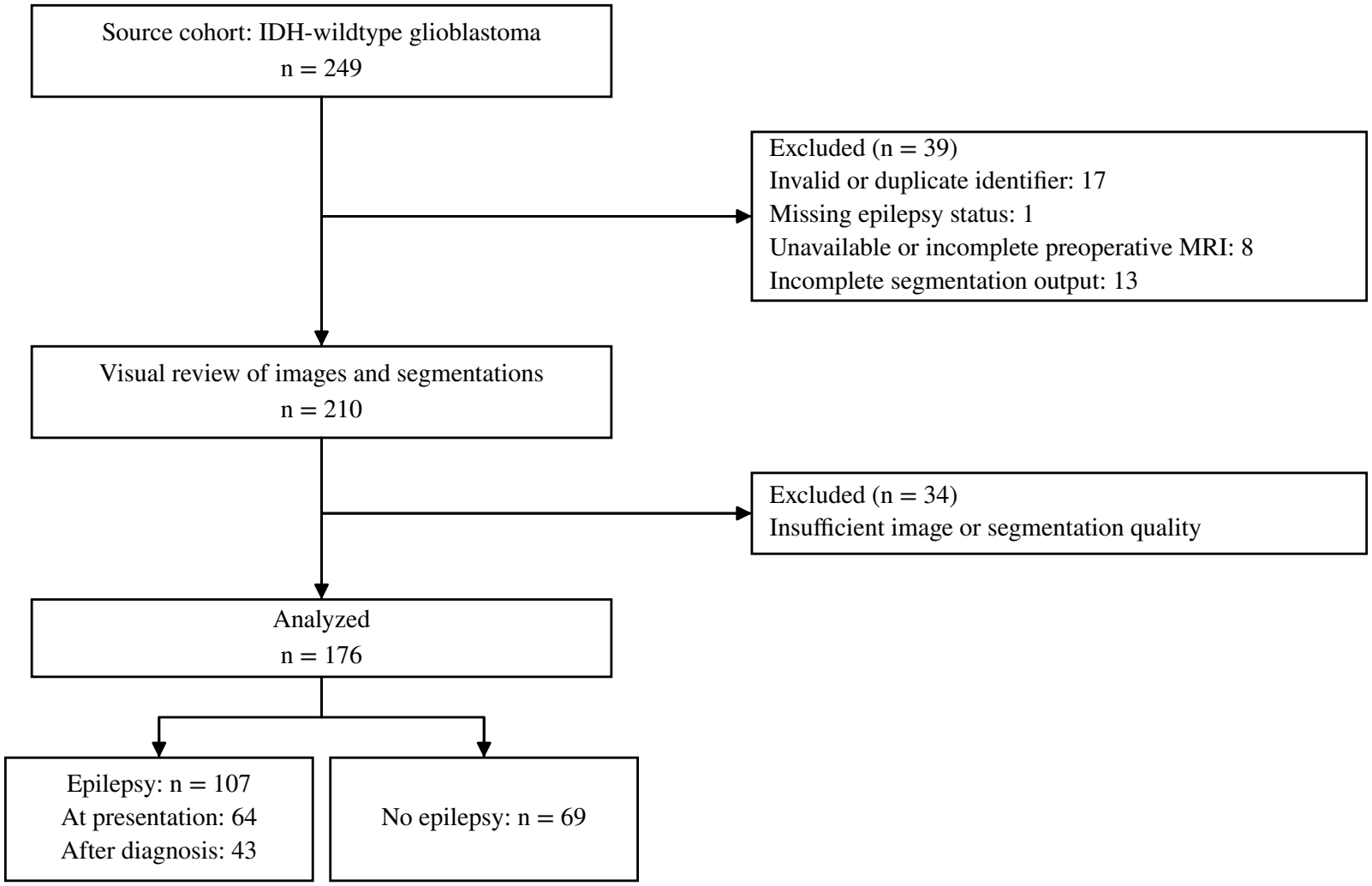
Flowchart of patient selection. Of 249 patients with IDH-wildtype glioblastoma in the source cohort, 39 were excluded before and 34 after visual review of images and segmentations, leaving 176 patients for analysis.

